# Characterizing Chronic Cough and Laryngeal Symptom Evaluation and Management in World Trade Center Health Program Patients

**DOI:** 10.64898/2026.11.28.26369179

**Authors:** Cristina Cusmai, Horacio Romero Castillo, Mathilda Monaghan, Leanne Goldberg, Amy Lee, Maaike van Gerwen, Benjamin Laitman

## Abstract

**Objective:** To characterize the otolaryngologic evaluation and management of chronic cough and laryngeal symptoms among World Trade Center (WTC)-exposed patients.

**Methods:** We retrospectively reviewed electronic medical records of WTC Health Program (and predecessor program) patients evaluated at an academic otolaryngology department in New York City from 2004 to 2023 for chronic cough, throat, respiratory, or voice-related symptoms. Demographics, occupation, exposure, diagnostic testing, diagnoses, treatments, and mental health histories were extracted.

**Results:** Of 3,118 patients evaluated, 1,491 met inclusion criteria. Throat complaints (33.7%) and persistent cough (18.3%) were the most common presenting symptoms. Laryngopharyngeal reflux was the most frequent diagnosis (58.4%), and proton pump inhibitors (87.1%) and H2 blockers (71.4%) were the most commonly prescribed treatments, although objective reflux testing was rare (0.2% underwent pH monitoring). Neuromodulators were prescribed to 36.4%; behavioral therapy and laryngeal nerve blocks were used in 5.9% and 6.6%. Depression, anxiety, and post-traumatic stress disorder were documented in 9.5%, 7.6%, and 7.5% of patients.

**Conclusions:** Chronic cough and laryngeal symptoms in this WTC-exposed cohort were managed predominantly with empiric antireflux therapy, with little objective confirmation of pathologic reflux, while therapies directed at laryngeal hypersensitivity were used less frequently. Laryngopharyngeal reflux may be over-attributed in this population.

## 1. Introduction

Chronic cough–defined as a cough lasting eight weeks or longer– affects approximately 9.6% of adults worldwide and often persists for years despite evaluation and treatment, imposing a significant physical, psychological, and social burden on patients.^1^ Most chronic cough is attributable to upper sinonasal, gastroesophageal reflux, or pulmonary disease, for which established diagnostic algorithms and empiric treatment strategies yield high success rates.^2^ However, approximately 30% of patients fail to respond to treatment directed at these etiologies or present without a clearly identifiable cause.^2^ If lasting more than 8 weeks, this condition, termed refractory chronic cough (RCC), has increasingly been recognized as a distinct clinical entity driven by laryngeal hypersensitivity and neurogenic mechanisms, in which peripheral or central sensitization of the cough reflex leads to an exaggerated and disproportionate cough response.^3^ These pathophysiologic processes have been described within several overlapping frameworks, including cough hypersensitivity syndrome, neurogenic laryngeal hypersensitivity, and vagal neuropathy.^4^ For the purposes of this study, we use the term neurogenic laryngeal hypersensitivity (NLH) to refer to this clinical entity, encompassing refractory chronic cough, chronic throat clearing, and unexplained cough that persist despite adequate treatment directed at more common cough etiologies. Chronic throat clearing and other nonspecific throat symptoms frequently accompany chronic cough within this spectrum and are commonly attributed to laryngopharyngeal reflux (LPR); we therefore consider them together with cough in this study. Despite growing recognition of these mechanisms, evaluation and management remain poorly standardized, and therapies directed at laryngeal hypersensitivity, including neuromodulators, behavioral cough suppression therapy, and laryngeal nerve blocks, are variably applied across centers.^5^

Environmental irritant exposure represents an important and underexplored contributor to chronic cough pathogenesis.^6^ Drawing on parallels with inflammatory skin disorders such as chronic itch, in which repeated cutaneous irritant exposure upregulates neuroimmune pathways, lowers sensory thresholds, and drives a self-perpetuating cycle of neurogenic inflammation, a similar process may underlie irritant-driven cough.^7^ Prolonged inhalation of particulate matter, volatile organic compounds, and aerosolized toxins may similarly sensitize airway mucosal neuroimmune circuits, promoting persistent inflammation, epithelial injury, and heightened cough reflex sensitivity. Population-based and occupational studies have consistently linked environmental irritant exposure to elevated rates of chronic cough compared to unexposed controls, supporting the broader relevance of this mechanism across exposure settings.^6,8–10^ Psychological comorbidities, including anxiety, depression, and post-traumatic stress disorder (PTSD), further amplify this burden, likely by reinforcing central sensitization pathways and lowering laryngeal sensory thresholds.^11–13^ These environmental and psychological factors may perpetuate a state of chronic laryngeal hypersensitivity, a framework with particular relevance to populations with high-intensity, prolonged irritant exposure, such as World Trade Center (WTC) responders and survivors.

WTC responders (rescue, recovery, and cleanup workers) and survivors (community members who lived, worked, or attended school in the affected area) were exposed to an unprecedented complex aerosolized mixture of asbestos, heavy metals, alkaline dust, polycyclic aromatic hydrocarbons, particulate matter, and volatile organic compounds.^14^ Thousands of responders and survivors experienced acute and prolonged inhalation exposure in the days and weeks following the collapse of the towers. WTC-exposed individuals have since demonstrated elevated rates of obstructive airway disease, reactive airway dysfunction syndrome, gastroesophageal reflux, and sinonasal disease, with pulmonary outcomes remaining the most extensively characterized sequelae.^15–18^ This population also carries a high burden of psychological comorbidity, including depression and PTSD,^19^ which may interact with and amplify cough-related symptoms.^11,12^ Laryngeal hypersensitivity has previously been described in WTC-exposed patients, with a potential role for respiratory retraining.^20^ Despite this, the patterns of diagnostic evaluation and management of chronic cough and NLH specifically within this population remain largely uncharacterized. The objective of this study was therefore to conduct a retrospective cohort analysis to characterize the diagnostic evaluation and management of chronic cough and laryngeal symptoms among patients enrolled in the WTC Health Program who were evaluated within the Department of Otolaryngology-Head and Neck Surgery at a large tertiary center.

## 2. Methods

### Study Population and Data

This retrospective study included patients evaluated in the Department of Otolaryngology–Head and Neck Surgery at the Icahn School of Medicine at Mount Sinai between 2004 and 2023 who had the WTC Health Program (WTCHP) listed as the payer of their medical services. The WTCHP, established in 2011 under the James Zadroga 9/11 Health and Compensation Act of 2010, provides both annual monitoring examinations and treatment for certified WTC-related conditions, including aerodigestive disorders such as chronic rhinosinusitis, asthma, upper airway hyperreactivity, and gastroesophageal reflux disease, at no cost to enrolled members. Prior to 2011, monitoring and treatment of WTC responders were provided through federally funded predecessor programs, and patients evaluated during that period were identified using the same payer criterion. For this study, WTC patients who were referred to the otolaryngologist and presented with **any of** the following chief complaints **or visit diagnoses** were included in this study: persistent cough, laryngeal hypersensitivity, laryngopharyngeal reflux, reactive airway dysfunction, vocal cord dysfunction, throat complaints, reflux, dyspnea, swallowing difficulties, phlegm production, hoarseness, or voice changes. This study was approved by the Mount Sinai Institutional Review Board (STUDY-22-01653).

Eligibility was based on chief complaints and on diagnoses recorded in the impression and plan of each otolaryngology visit. Eight chief complaints qualified (persistent cough, throat complaints, reflux, dyspnea, swallowing difficulties, phlegm production, hoarseness, and voice changes), as did four visit diagnoses (laryngeal hypersensitivity, laryngopharyngeal reflux, reactive airway dysfunction, and vocal cord dysfunction); patients could meet more than one criterion. These criteria were selected to capture the range of presentations potentially consistent with NLH, including symptoms and diagnoses commonly attributed to other causes, such as laryngopharyngeal reflux. Because response to prior treatment was not systematically documented before referral, we could not determine whether patients met criteria for refractory chronic cough; we therefore describe the cohort as having chronic cough and laryngeal symptoms rather than confirmed NLH. A diagnosis of laryngeal hypersensitivity was recorded only when documented by the treating otolaryngologist.

Electronic medical records of initial and subsequent visits to the Department of Otolaryngology–Head and Neck Surgery were reviewed to extract demographic, clinical, diagnostic, and treatment data, which were stored using Research Electronic Data Capture Software (REDCap). Demographic variables included age at exposure, sex, race, ethnicity, and body mass index (BMI). Age at exposure was calculated using the date of birth and September 11, 2001. Race and ethnicity were recorded as documented in the medical record; race categories included White, Black, Asian, and other or more than one race. For both race and ethnicity, unknown and unreported variables were combined into one category. The following clinical information was obtained from the medical records: reason for each visit, date and number of otolaryngology visits, chronic sinusitis criteria, follow-up tests and their results, visit diagnoses, and treatment. We also collected information on mental health disorders, such as depression, anxiety, and post-traumatic stress disorder (PTSD), which were abstracted from the past medical history documented at the first otolaryngology visit.

The electronic medical record notes of the annual visits to the WTCHP clinic were reviewed for information on occupation at the time of exposure and included construction, law enforcement (police officers and firefighters), sanitation workers, and other (e.g., media, finance, food and material delivery, and miscellaneous professions). Through linkage with the WTCHP Data Center Registry, arrival date and length of exposure, as measured by effort months to the WTC site, were obtained. Acute exposure was classified as high intensity (arrival between the morning of September 11 and the end of September 12, 2001) or lower intensity (arrival on or after September 13, 2001).

## Statistical analysis

Descriptive statistics were performed to summarize patient characteristics, diagnostic testing patterns, clinical findings, and treatments. Continuous variables are reported as means ± standard deviation (SD) or, when skewed, as medians with interquartile ranges (IQR), and categorical variables as n (%), with denominators specified when they differ from the full cohort. Test results are summarized among patients with an interpretable (normal or abnormal) result; patients without a test or an interpretable result were not counted as normal. To describe changes over time, patients were grouped by year of first otolaryngology visit (2004–2015 and 2016–2023), corresponding to publication of the CHEST guideline on unexplained chronic cough in 2016, and groups were compared with chi-square tests. All analyses were performed using SAS software, version 9.4 (SAS Institute Inc); analyses added during revision were performed in Python (version 3.13; pandas and SciPy).

This study was approved by the Institutional Review Board of the Icahn School of Medicine at Mount Sinai (STUDY-22-01653) and was conducted in accordance with the institution’s guidelines for the protection of human subjects. The requirement for informed consent was waived by the IRB because the research involved no more than minimal risk and used only previously collected clinical data; data are reported in aggregate only, with no identifiable patient information.

## 3. Results

### 3.1 Patient Characteristics

In total, 3,118 patients with WTCHP coverage were evaluated by the Department of Otolaryngology– Head and Neck Surgery at Mount Sinai from 2004 through 2023. Of these, 1,491 (47.8%) met inclusion criteria based on presenting features of chronic cough and laryngeal-related symptoms (Table 1). The average age at the time of WTC exposure was 38.4±8.3 years, and the median duration of exposure to the WTC site was 2.6 (IQR 0.2–6.7) effort months. The majority of patients were male (n = 1,216; 81.6%). Most were White (n = 863; 57.9%) or Black (n = 123; 8.2%), and race was unknown or unreported for 479 (32.1%); 237 (15.9%) were identified as Hispanic. The most common occupation at the time of exposure was law enforcement (n = 774; 51.9%), followed by other occupations (n = 293; 19.7%), construction (n = 274; 18.4%), and sanitation (n = 112; 7.5%). A total of 913 patients (61.2%) had high-intensity acute exposure (arrival by the end of September 12, 2001). At the time of the first otolaryngology evaluation, the average BMI was 30.5±5.4 kg/m^2^. Patients had a median of 2 otolaryngology visits (IQR 1–3; range 1–13), and 883 (59.2%) had two or more. First visits occurred in 2004–2015 for 568 patients (38.1%) and in 2016–2023 for 920 (61.7%).

**Table 1.** Characteristics, diagnostic evaluation, diagnoses, and treatments of the cohort with chronic cough-related symptoms (n = 1,491) among 3,118 World Trade Center Health Program patients evaluated by otolaryngology, 2004–2023.

| **Characteristic** | **n (%)** |
|---|---|
| **Cohort** |  |
| Total patients evaluated by otolaryngology | 3,118 |
| Patients with chronic cough-related symptoms (cough cohort) | 1,491 (47.8%) |
| **Patient characteristics** |  |
| Age at WTC exposure, mean ± SD, years | 38.4 ± 8.3 |
| Duration of exposure to WTC site, median (IQR), effort months | 2.6 (0.2–6.7) |
| Sex, male | 1,216 (81.6%) |
| BMI at first otolaryngology visit, mean ± SD, kg/m<sup>2</sup> | 30.5 ± 5.4 |
| Race — White | 863 (57.9%) |
| Race — Black | 123 (8.2%) |
| Race — Asian or other/more than one race | 26 (1.7%) |
| Race — Unknown or unreported | 479 (32.1%) |
| Ethnicity — Hispanic | 237 (15.9%) |
| Occupation at time of exposure — Law enforcement | 774 (51.9%) |
| Occupation at time of exposure — Construction | 274 (18.4%) |
| Occupation at time of exposure — Sanitation | 112 (7.5%) |
| Occupation at time of exposure — Other | 293 (19.7%) |
| Occupation at time of exposure — Unknown or unreported | 38 (2.5%) |
| High-intensity acute exposure (arrival by end of September 12, 2001) | 913 (61.2%) |
| Otolaryngology visits, median (IQR) | 2 (1–3) |
| Two or more otolaryngology visits | 883 (59.2%) |
| First otolaryngology visit, 2004–2015 | 568 (38.1%) |
| First otolaryngology visit, 2016–2023 | 920 (61.7%) |
| First otolaryngology visit, period not stated | 3 (0.2%) |
| **Reason for cough-related consultation\*** |  |
| Presented with at least one qualifying chief complaint | 1,173 (78.7%) |
| Included on the basis of a qualifying visit diagnosis | 318 (21.3%) |
| Throat complaints | 502 (33.7%) |
| Persistent cough | 273 (18.3%) |
| Reflux symptoms | 262 (17.6%) |
| Voice changes | 243 (16.3%) |
| Hoarseness | 194 (13.0%) |
| Phlegm production | 173 (11.6%) |
| Swallowing difficulties | 172 (11.5%) |
| Dyspnea | 102 (6.8%) |
| Cough documented as chief complaint | 496 (33.3%) |
| **Diagnostic evaluation and findings** |  |
| Transnasal flexible laryngoscopy / nasal endoscopy performed | 1,316 (88.3%) |
| Patients with an available endoscopy report | 1,301 (87.3%) |
| Inflammatory findings (chronic rhinitis / LPR-associated laryngeal changes)‡ | 1,251 (96.2%) |
| Other findings (scarring, polyps, vocal fold nodules, abnormal vocal fold motion)‡ | 50 (3.8%) |
| Vocal cord dysfunction as an endoscopic finding‡ | 10 (0.8%) |
| Pulmonary function testing performed | 1,283 (86.0%) |
| Patients with an interpretable pulmonary function test result | 1,176 (78.9%) |
| Abnormal pulmonary function test (obstructive/restrictive pattern)§ | 404 (34.4%) |
| Esophagogastroduodenoscopy performed | 822 (55.1%) |
| Patients with available esophagogastroduodenoscopy results | 665 (44.6%) |
| Abnormal esophagogastroduodenoscopy (gastritis, esophagitis, duodenitis, hiatal hernia)¶ | 466 (70.1%) |
| pH probe testing performed | 3 (0.2%) |
| Bronchodilator response testing performed | 227 (15.2%) |
| Methacholine challenge testing performed | 152 (10.2%) |
| Patients with an interpretable methacholine challenge result | 115 (7.7%) |
| Bronchial hyperresponsiveness on methacholine challenge# | 44 (38.3%) |
| Patients with interpretable results on at least two of the three primary tests | 1,021 (68.5%) |
| Abnormal findings on at least two of the three primary tests** | 181 (17.7%) |
| Abnormal pulmonary function test + abnormal esophagogastroduodenoscopy†† | 138 (24.8%) |
| Abnormal esophagogastroduodenoscopy + abnormal nasal endoscopy†† | 33 (6.8%) |
| Abnormal pulmonary function test + abnormal nasal endoscopy†† | 26 (3.2%) |
| Abnormal findings on all three tests‡‡ | 8 (1.9%) |
| **Most common clinical diagnoses\*** |  |
| Chronic rhinitis | 1,058 (71.0%) |
| Laryngopharyngeal reflux§§ | 871 (58.4%) |
| Deviated septum | 568 (38.1%) |
| Turbinate hypertrophy | 476 (31.9%) |
| Vocal cord dysfunction (clinical diagnosis) | 61 (4.1%) |
| Laryngeal hypersensitivity | 54 (3.6%) |
| **Treatment\*** |  |
| Proton pump inhibitors | 1,298 (87.1%) |
| Nasal steroids | 1,260 (84.5%) |
| H<sub>2</sub> blockers | 1,065 (71.4%) |
| Inhaled corticosteroids | 663 (44.5%) |
| Albuterol | 972 (65.2%) |
| Saline sprays | 618 (41.4%) |
| Neuromodulators (gabapentin, amitriptyline, tramadol) | 542 (36.4%) |
| Laryngeal nerve blocks | 99 (6.6%) |
| Behavioral therapy | 88 (5.9%) |
| **Mental health diagnoses at first otolaryngology visit** |  |
| At least one documented mental health diagnosis | 246 (16.5%) |
| Depression | 141 (9.5%) |
| Anxiety | 113 (7.6%) |
| Post-traumatic stress disorder | 112 (7.5%) |
| Other mental health diagnosis | 17 (1.1%) |

Table 1 footnotes. Percentages are calculated using the cohort denominator (n = 1,491) unless otherwise noted.
\* Reason-for-consultation, diagnosis, treatment, and mental-health categories are not mutually exclusive; percentages may sum to more than 100%.
‡ Among the 1,301 patients with an available endoscopy report.
§ Among the 1,176 patients with an interpretable pulmonary function test result.
¶ Among the 665 patients with available esophagogastroduodenoscopy results.
\# Among the 115 patients with an interpretable methacholine challenge result.
\*\* Among the 1,021 patients with interpretable results on at least two of the three primary tests (pulmonary function testing, esophagogastroduodenoscopy, and nasal endoscopy). These findings apply only to patients who underwent multiple tests.
†† Pairwise overlap percentages use the number of patients with interpretable results on both tests in that pair as the denominator (pulmonary function + esophagogastroduodenoscopy, n = 557; esophagogastroduodenoscopy + nasal endoscopy, n = 485; pulmonary function + nasal endoscopy, n = 817). The 8 patients with abnormal findings on all three tests are counted in each pairwise overlap.
‡‡ Among the 419 patients with interpretable results on all three tests.
§§ Laryngopharyngeal reflux was also an inclusion criterion. Among the 1,173 patients who presented with a qualifying chief complaint, 561 (47.8%) received this diagnosis.
Vocal cord dysfunction as an endoscopic finding (n = 10) is distinct from a clinical diagnosis of vocal cord dysfunction (n = 61).

### 3.2 Reason for cough-related consultation

The most common chief complaint at evaluation was throat complaints (n = 502; 33.7%), followed by persistent cough (n = 273; 18.3%) and reflux symptoms (n = 262; 17.6%). Voice changes (n = 243; 16.3%), hoarseness (n = 194; 13.0%), phlegm production (n = 173; 11.6%), swallowing difficulties (n = 172; 11.5%), and dyspnea (n = 102; 6.8%) were also reported. In addition to the 273 patients presenting with persistent cough, cough was documented as a criterion for chronic sinusitis in others; in total, 496 patients (33.3%) had cough documented as either a chief complaint or a sinusitis criterion. Overall, 1,173 patients (78.7%) presented with at least one qualifying chief complaint; the remaining 318 were included on the basis of a qualifying visit diagnosis, nearly all (n = 310) laryngopharyngeal reflux. Because patients could present with more than one complaint, categories are not mutually exclusive.

### 3.3 Diagnostic Evaluation and Findings

The majority of patients underwent nasal endoscopy, including flexible nasopharyngolaryngoscopy (n = 1,316; 88.3%). Among the 1,301 patients with an available report, common inflammatory findings were observed in 1,251 (96.2%), including chronic rhinitis within the nasal cavity and laryngeal inflammatory changes such as mild erythema and post-cricoid edema. Less common structural or functional abnormalities were identified in 50 (3.8%), including vocal fold scarring, vocal fold nodules, nasal polyps, and abnormal vocal fold motion. Abnormal vocal fold motion consistent with vocal cord dysfunction was observed in 10 of these patients (0.8%); a clinical diagnosis of vocal cord dysfunction was ultimately made in 61 patients (4.1%), as reported below.

Pulmonary function testing was performed in 1,283 patients (86.0%); of the 1,176 with an interpretable result, 404 (34.4%) had an abnormal obstructive or restrictive pattern; results for the remaining 107 could not be classified from the available report. A little over half of the patients underwent esophagogastroduodenoscopy (n = 822; 55.1%), whereas only three patients (n = 3; 0.2%) received pH probe testing. Among patients with available esophagogastroduodenoscopy results, 466 of 665 (70.1%) demonstrated abnormal findings consistent with gastritis, esophagitis, duodenitis, or hiatal hernia. Bronchodilator response testing was performed in 227 patients (15.2%) and methacholine challenge testing in 152 (10.2%); of the 115 with an interpretable methacholine challenge result, 44 (38.3%) demonstrated bronchial hyperresponsiveness.

Among the 1,021 patients with interpretable results on at least two of the three most common tests (pulmonary function testing, esophagogastroduodenoscopy, and nasal endoscopy), 181 (17.7%) had abnormal results on at least two. The most common overlap was between abnormal pulmonary function testing and abnormal esophagogastroduodenoscopy (138 of 557 patients with both results; 24.8%), followed by abnormal esophagogastroduodenoscopy and nasal endoscopy (33 of 485; 6.8%) and abnormal pulmonary function testing and nasal endoscopy (26 of 817; 3.2%). Among the 419 patients with interpretable results on all three tests, 8 (1.9%) had abnormal findings on all three. These findings apply only to patients who underwent multiple tests.

The most frequently documented otolaryngologic diagnoses were chronic rhinitis (n = 1,058; 71.0%), laryngopharyngeal reflux (n = 871; 58.4%), deviated septum (n = 568; 38.1%), and turbinate hypertrophy (n = 476; 31.9%). Less common laryngeal diagnoses included vocal cord dysfunction (n = 61; 4.1%) and laryngeal hypersensitivity (n = 54; 3.6%). Because a diagnosis of laryngopharyngeal reflux was also an inclusion criterion, we examined it among the 1,173 patients who presented with a qualifying chief complaint: 561 (47.8%) received this diagnosis, including 287 of 502 (57.2%) presenting with throat complaints and 125 of 273 (45.8%) presenting with persistent cough.

### 3.4 Treatment Patterns

Pharmacologic management was the predominant therapeutic approach. Proton pump inhibitors were prescribed most frequently (n = 1,298; 87.1%), followed by nasal steroids (n = 1,260; 84.5%) and H₂ blockers (n = 1,065; 71.4%). Inhaled corticosteroids were prescribed to 663 patients (44.5%), albuterol to 972 (65.2%), and saline sprays to 618 (41.4%). Of the non-reflux, non-respiratory therapeutic management, neuromodulators, like gabapentin, amitriptyline, and tramadol, were prescribed to 542 patients (36.4%), while behavioral therapy (n = 88; 5.9%) and laryngeal nerve blocks (n = 99; 6.6%) were used least often.

### 3.5 Changes over time

Among patients with linked visit and treatment records, compared with those first evaluated in 2004– 2015 (n = 567), those first evaluated in 2016–2023 (n = 919) less often presented with persistent cough (15.8% vs. 22.4%; p = 0.002) and were less often prescribed proton pump inhibitors (83.2% vs. 93.1%), H₂ blockers (66.9% vs. 78.5%), and neuromodulators (30.8% vs. 45.7%) (all p < 0.001), as well as laryngeal nerve blocks (5.4% vs. 8.6%; p = 0.02). Laryngeal hypersensitivity was diagnosed less often in the later period (2.8% vs. 4.9%; p = 0.049), whereas the frequency of laryngopharyngeal reflux diagnoses (59.6% vs. 56.6%; p = 0.28) and use of behavioral therapy (5.5% vs. 6.5%; p = 0.51) did not differ significantly. Because diagnoses and treatments were recorded across all available visits, patients first evaluated earlier had longer potential follow-up.

### 3.6 Mental health comorbidities

At the first otolaryngology visit, 246 patients (16.5%) had at least one documented mental health diagnosis: 141 (9.5%) had depression, 113 (7.6%) had anxiety, 112 (7.5%) had PTSD, and 17 (1.1%) had another mental health diagnosis. The prevalence of any mental health diagnosis was similar among patients whose first-visit complaints included persistent cough (39 of 205; 19.0%) or throat complaints (56 of 328; 17.1%). PTSD was documented in 10.2% of patients presenting with persistent cough and 12.8% of those presenting with dyspnea (10 of 78), compared with 7.5% overall.

## 4. Discussion

Chronic cough and laryngeal symptoms, particularly nonspecific throat complaints and persistent cough, were highly prevalent among WTC-exposed individuals referred for otolaryngologic evaluation. Persistent cough was the presenting complaint in fewer than one in five patients, although cough was documented in some form in one-third, whereas throat complaints were the most common reason for evaluation; our findings therefore describe a broader spectrum of laryngeal symptoms rather than chronic cough alone. The CHEST Expert Panel noted that “WTC cough” is likely multifactorial, with asthma, rhinitis, laryngeal syndromes, and gastroesophageal reflux disease (GERD) contributing to symptoms, with an association being found between GERD and cough in responders.^21^ These findings provide a systematic characterization of how chronic cough and laryngeal symptoms are evaluated and managed in this cohort by otolaryngologists. Laryngopharyngeal reflux (LPR) was the most frequently assigned diagnosis, made in nearly half of patients who presented with a qualifying symptom (47.8%) and more than half of those presenting with throat complaints (57.2%), and anti-reflux therapy the most frequently prescribed treatment, yet objective confirmation of pathologic reflux was rare. These findings suggest that LPR may be over-attributed in this population on the basis of nonspecific symptoms and laryngoscopic findings, and that laryngeal hypersensitivity may represent an alternative or coexisting mechanism in some patients. This concern applies particularly to patients presenting with nonspecific throat complaints, which are frequently attributed to LPR without objective testing. Therapies directed at laryngeal hypersensitivity, including neuromodulators, behavioral cough suppression therapy, and laryngeal nerve blocks, were used less frequently than anti-reflux therapy; however, because our data do not establish which patients were appropriate candidates for these therapies, these rates should be interpreted descriptively rather than as evidence of underuse.

The high prevalence of LPR-associated laryngeal findings and upper airway inflammatory changes in this cohort is consistent with prior studies of WTC-exposed populations.^16–18^ However, these findings should be interpreted cautiously. Although 87.1% of patients were treated with proton pump inhibitors and 71.4% received H_2_ receptor antagonists, objective reflux testing was rarely performed, with only three patients (0.2%) undergoing ambulatory pH monitoring. Empiric acid suppression is similarly common in the broader WTC Health Program General Responder Cohort, in which approximately 68% of members with gastroesophageal reflux disease reported proton pump inhibitor use and most reported no resolution of symptoms.^17^ While more than half of patients underwent esophagogastroduodenoscopy, not all demonstrated evidence of esophagitis or other reflux-related pathology. Consequently, in many patients, LPR appears to be assigned as a presumptive clinical explanation for chronic throat symptoms or cough rather than being confirmed by objective evidence of pathologic reflux. While empiric treatment is guideline-supported as a first step, the absence of objective reflux confirmation makes it difficult to distinguish true acid-mediated laryngopharyngeal reflux from NLH with reflux-like symptoms, a distinction with meaningful therapeutic implications in this context.^22^ Neuromodulators were prescribed to 36.4% of patients and behavioral therapy to 5.9%. Behavioral cough suppression therapy has been shown to produce clinically meaningful cough reduction in refractory chronic cough,^23^ and surveys of otolaryngology providers suggest that neuromodulators and speech therapy are used inconsistently relative to guideline recommendations.^5^ Because the indication for these therapies could not be determined from our data, we cannot conclude that they were underused. Nonetheless, the lower rates may in part reflect limited recognition of laryngeal hypersensitivity as a distinct entity, variable access to speech-language pathology services, and the absence of standardized care protocols during much of the study period, which preceded the 2016 CHEST guideline recommending gabapentin and multimodality speech pathology therapy for unexplained chronic cough.^24^ Among patients first evaluated after 2016, use of proton pump inhibitors and H₂ blockers was lower; however, use of neuromodulators was also lower and use of behavioral therapy did not change, suggesting that these recommendations had not translated into greater use of these therapies in this setting. These comparisons are limited by longer follow-up among patients first seen earlier. Furthermore, our results also demonstrate that structural abnormalities of the larynx were uncommon. This finding suggests that chronic cough in this population is unlikely to be explained solely by fixed anatomic abnormalities and may instead reflect functional or inflammatory mechanisms, including NLH, in appropriately selected patients.

Any documented psychological comorbidity was present in 16.5% of the cohort. Rates of depression (9.5%) and PTSD (7.5%) were comparable to those reported in the broader WTC literature (8.8% and 11.1%, respectively, among WTC rescue, recovery, and cleanup workers), although mental health diagnoses may be under-documented in otolaryngology records.^19^ PTSD and anxiety are associated with heightened autonomic arousal, lowered laryngeal sensory thresholds, and central sensitization of the cough reflex, all recognized contributors to cough hypersensitivity and NLH.^11,13,25^ The prevalence of any mental health diagnosis among patients presenting with persistent cough or throat complaints was similar to that of the overall cohort, although PTSD was more frequent among patients presenting with persistent cough or dyspnea. Given the modest prevalence of documented psychological comorbidity, these conditions are unlikely to account for most chronic cough in this cohort; however, in affected patients, addressing them through integrated mental health referral, behavioral cough suppression therapy, and possibly mind-body interventions may be a useful component of care.

This study has several limitations as a retrospective design. Chief complaint and diagnostic categories were abstracted from free text in the electronic health record rather than collected prospectively using standardized symptom instruments; some misclassification or overlap between categories is possible and could not be fully reconciled. The low rate of objective reflux testing that motivates much of our discussion is a limitation of the underlying clinical data and precludes definitive determination of how many LPR diagnoses in this cohort reflect true pathologic reflux versus NLH with reflux-like symptoms. These data were captured from a single tertiary academic otolaryngology department, which may limit generalizability to other WTC Health Program sites or to non-WTC-exposed cohorts with chronic cough. Our cohort consisted of symptomatic WTCHP members referred for specialty evaluation and is therefore likely not representative of the overall WTC-exposed population; we were also unable to specify the WTCHP enrollment groups (e.g., responders versus survivors) represented. In addition, WTCHP members receive care for certified conditions at no cost, which may increase access to diagnostic testing and treatment relative to other populations and further limit generalizability. Referral data from annual monitoring visits were not available, so we could not assess selection between members referred for otolaryngologic evaluation and those who attended. Race and ethnicity were unknown or unreported for approximately one-third of patients. Comparisons by period of first visit are descriptive and are affected by differences in follow-up time, as diagnoses and treatments were recorded across all available visits. Because first visits spanned nearly two decades, patients first evaluated many years after 2001 may have had additional occupational or environmental exposures, and clinical practice changed over the study period. Mental health diagnoses were abstracted from otolaryngology records and may be under-ascertained. Because an LPR diagnosis was one of the inclusion criteria, the overall prevalence of LPR overstates its frequency among symptomatic patients; we therefore also report LPR among patients who presented with a qualifying chief complaint. Test results were classified from free-text reports during chart review, and results that could not be classified were excluded from denominators. Lastly, symptom severity and response to treatment were not systematically documented for patients in any diagnostic or treatment group, precluding assessment of treatment effectiveness. Even with complete outcome data, retrospective comparisons between treatments would be vulnerable to confounding by indication, as treatment decisions depend on multiple patient and provider factors; such comparisons were beyond the scope of this study.

## 5. Conclusions

In this large cohort of WTC-exposed patients referred for otolaryngologic evaluations of chronic cough and related laryngeal symptoms, LPR was the most common diagnosis and anti-reflux therapy was the most common treatment, despite minimal confirmation of pathologic reflux. These findings suggest that LPR may be over-attributed in this population and that laryngeal hypersensitivity may be an alternative or coexisting mechanism in some patients, for whom therapies such as neuromodulators, behavioral cough suppression therapy, and laryngeal nerve blocks may be appropriate. Future work should prioritize prospective, standardized assessment of reflux status alongside structured screening for NLH in WTC-exposed patients presenting with chronic cough or throat symptoms. Studies incorporating longitudinal symptom outcomes are also needed to determine whether earlier recognition and treatment of NLH improves outcomes relative to continued empiric anti-reflux treatment. Development and implementation of a standardized diagnostic and treatment algorithm for chronic cough within the WTC Health Program clinical network could help reduce variability in care and ensure that patients with laryngeal hypersensitivity are identified and offered appropriate treatment.

## Funding and conflicts of interest

This work received no specific funding. The authors declare no conflicts of interest.

## Author contributions (CRediT)

Cristina Cusmai: Investigation, Data curation, Formal analysis, Writing – original draft, Writing – review & editing. Horacio Romero Castillo: Investigation, Data curation, Formal analysis, Writing – original draft, Writing – review & editing. Mathilda Monaghan: Data curation, Writing – original draft, Writing – review & editing. Leanne Goldberg: Writing – original draft, Writing – review & editing. Amy Lee: Writing – original draft, Writing – review & editing. Maaike van Gerwen: Methodology, Writing – original draft, Writing – review & editing. Benjamin L. Laitman: Conceptualization, Supervision, Writing – original draft, Writing– review & editing.

## Data Availability

All data produced in the present work are contained in the manuscript

## Notes

### Competing Interest Statement

The authors have declared no competing interest.

### Author Declarations

Ethics committee/IRB of the Icahn School of Medicine at Mount Sinai gave ethical approval for this work

## References

1. Song WJ, Chang YS, Faruqi S, et al. The global epidemiology of chronic cough in adults: a systematic review and meta-analysis. Eur Respir J. 2015;45(5):1479–1481. doi:10.1183/09031936.00218714

2. Hu X, Zhang K, Liu T, Zhu XJ. Chronic cough: a review and prospects. Medicine (Baltimore). 2025;104(41):e45162. doi:10.1097/MD.0000000000045162

3. Zhang M, Morice AH, Si F, et al. New insights into refractory chronic cough and unexplained chronic cough: a 6-year ambispective cohort study. Allergy Asthma Immunol Res. 2023;15(6):795–811. doi:10.4168/aair.2023.15.6.795

4. Chung KF, Mazzone SB. Chronic cough hypersensitivity as a neuropathic disorder: implications for management and new treatments. Annu Rev Med. 2026;77(1):449–462. doi:10.1146/annurev-med-050224-124414

5. Demirjian NL, Lever A, Yip H. Identifying practice gaps among otolaryngology providers for the treatment of chronic cough. OTO Open. 2024;8(2):e143. doi:10.1002/oto2.143

6. Kim H, Lai K, Cisse T, Wei X, Ge E. Association between air pollution and chronic cough: Evidence from a systematic review and meta-analysis of observational studies. Environ Res. 2026;297:124108. doi:10.1016/j.envres.2026.124108

7. Pecova T, Kocan I, Vysehradsky R, Pecova R. Itch and cough – similar role of sensory nerves in their pathogenesis. Physiol Res. 2020;69(Suppl 1):S43–S54. doi:10.33549/physiolres.934403

8. Groneberg DA, Nowak D, Wussow A, Fischer A. Chronic cough due to occupational factors. J Occup Med Toxicol. 2006;1:3. doi:10.1186/1745-6673-1-3

9. Antao VC, Pallos LL, Graham SL, et al. 9/11 residential exposures: the impact of World Trade Center dust on respiratory outcomes of Lower Manhattan residents. Int J Environ Res Public Health. 2019;16(5):798. doi:10.3390/ijerph16050798

10. Prezant DJ, Weiden M, Banauch GI, et al. Cough and bronchial responsiveness in firefighters at the World Trade Center site. N Engl J Med. 2002;347(11):806–815. doi:10.1056/NEJMoa021300

11. Wang H, Zhang T, Yu L, Xu X. From psychogenic cough to somatic cough syndrome. Clin Respir J. 2026;20(1):e70152. doi:10.1111/crj.70152

12. Xiang B, Lin M, Rui Y, et al. Underlying mechanisms of comorbidity between chronic cough and depression: a review. Lung. 2026;204(1):20. doi:10.1007/s00408-026-00884-0

13. Ando A, Smallwood D, McMahon M, Irving L, Mazzone SB, Farrell MJ. Neural correlates of cough hypersensitivity in humans: evidence for central sensitisation and dysfunctional inhibitory control. Thorax. 2016;71(4):323–329. doi:10.1136/thoraxjnl-2015-207425

14. Lioy PJ, Weisel CP, Millette JR, et al. Characterization of the dust/smoke aerosol that settled east of the World Trade Center (WTC) in lower Manhattan after the collapse of the WTC 11 September 2001. Environ Health Perspect. 2002;110(7):703–714. doi:10.1289/ehp.02110703

15. Banauch GI, Alleyne D, Sanchez R, et al. Persistent hyperreactivity and reactive airway dysfunction in firefighters at the World Trade Center. Am J Respir Crit Care Med. 2003;168(1):54–62. doi:10.1164/rccm.200211-1329OC

16. Liu X, Yip J, Zeig-Owens R, et al. The effect of World Trade Center exposure on the timing of diagnoses of obstructive airway disease, chronic rhinosinusitis, and gastroesophageal reflux disease. Front Public Health. 2017;5:2. doi:10.3389/fpubh.2017.00002

17. Dasaro CR, Sabra A, Sacks HS, et al. Gastroesophageal reflux disease in the World Trade Center Health Program General Responder Cohort. Am J Ind Med. 2025;68(5):473–483. doi:10.1002/ajim.23721

18. Mears MJ, Aslaner DM, Barson CT, Cohen MD, Gorr MW, Wold LE. Health effects following exposure to dust from the World Trade Center disaster: an update. Life Sci. 2022;289:120147. doi:10.1016/j.lfs.2021.120147

19. Stellman JM, Smith RP, Katz CL, et al. Enduring mental health morbidity and social function impairment in World Trade Center rescue, recovery, and cleanup workers: the psychological dimension of an environmental health disaster. Environ Health Perspect. 2008;116(9):1248–1253. doi:10.1289/ehp.11164

20. McCabe D, Altman KW. Laryngeal hypersensitivity in the World Trade Center-exposed population: the role for respiratory retraining. Am J Respir Crit Care Med. 2012;186(5):402–403. doi:10.1164/rccm.201205-0808OE

21. Tarlo SM, Altman KW, Oppenheimer J, et al. Occupational and environmental contributions to chronic cough in adults: CHEST Expert Panel Report. Chest. 2016;150(4):894–907. doi:10.1016/j.chest.2016.07.029

22. Yadlapati R, Weissbrod P, Walsh E, et al. The San Diego Consensus for laryngopharyngeal symptoms and laryngopharyngeal reflux disease. Am J Gastroenterol. 2026;121(2):322–336. doi:10.14309/ajg.0000000000003482

23. Yi B, Wang S, Xu X, Yu L. Efficacy of behavioral cough suppression therapy for refractory chronic cough or unexplained chronic cough: a meta-analysis of randomized controlled trials. Ther Adv Respir Dis. 2024;18:17534666241305952. doi:10.1177/17534666241305952

24. Gibson P, Wang G, McGarvey L, et al. Treatment of unexplained chronic cough: CHEST guideline and expert panel report. Chest. 2016;149(1):27–44. doi:10.1378/chest.15-1496

25. Fonkoue IT, Marvar PJ, Norrholm S, et al. Symptom severity impacts sympathetic dysregulation and inflammation in post-traumatic stress disorder (PTSD). Brain Behav Immun. 2020;83:260–269. doi:10.1016/j.bbi.2019.10.021

